# Health insurance, migration, and social inequalities in cervical and breast cancer screening among Colombian women: A cross-sectional analysis of the 2025 National Demographic and Health Survey

**DOI:** 10.64898/2026.12.15.26370544

**Authors:** Sebastián Galvis-Acevedo, Jhojan Leandro Londoño-Gallego, Laura Sofia Jaramillo-Aguirre

## Abstract

Cervical and breast cancer screening coverage in Colombia remains below international targets, and little is known about how health insurance, Venezuelan migration, armed-conflict victimization, and disability shape access at the national level. We analyzed data from the 2025 Colombian National Demographic and Health Survey (ENDS 2025), a nationally representative household survey conducted between May 2024 and January 2025. For cervical screening, we included women aged 25–65 years who had initiated vaginal sexual intercourse and had not undergone hysterectomy (n = 25,067); for mammography, we included women aged 50–69 years (n = 16,750). The outcomes were not being up to date with cervical screening (no cytology, human papillomavirus test, or visual inspection within the past three years) and having no mammogram within the past three years. We estimated weighted prevalences and prevalence ratios (PRs) using Poisson regression, accounting for the complex survey design.

Overall, 20.4% (95% CI: 19.1–21.8) of women were not up to date with cervical screening, and 42.4% (95% CI: 39.8–45.0) had no recent mammogram. In adjusted analyses, being uninsured (PR 1.91; 95% CI: 1.61–2.27) and being enrolled in the subsidized insurance scheme (PR 1.27; 1.17–1.37) were associated with not being up to date with cervical screening, as were being born in Venezuela (PR 1.27; 1.09–1.49), having no schooling or only primary education (PR 1.63; 1.47–1.81), and self-identifying as Indigenous (PR 1.24; 1.09–1.41). The gap among migrant women depended on the insurance scheme: it was not observed among women in the contributory scheme (PR 0.94; 0.55–1.59), but it was present among those in the subsidized scheme (PR 1.26; 1.04–1.53) and among uninsured women (PR 1.45; 1.09–1.92). A similar pattern was observed for mammography (uninsured, PR 1.66; 1.43–1.92; born in Venezuela, PR 1.17; 1.02–1.34). Armed-conflict victimization and disability were not independently associated with either outcome.

Inequalities in cancer screening in Colombia follow the structure of the health insurance system and overlap with migration status, education, and ethnicity. Expanding effective health insurance enrollment among Venezuelan migrant women and strengthening organized screening within the subsidized scheme could reduce these gaps.

## Introduction

Cervical cancer is largely preventable through human papillomavirus (HPV) vaccination and screening. Nevertheless, it caused approximately 369,000 deaths worldwide in 2023, and age-standardized mortality was more than seven times higher in low-income than in high-income countries [1]. The absolute number of cases and deaths is projected to keep rising through 2050. The World Health Organization (WHO) strategy for the elimination of cervical cancer sets the target of screening 70% of women with a high-performance test by the ages of 35 and 45 years [2]. In 2019, screening coverage remained far below this target in most low- and middle-income countries [3]. Breast cancer is the most frequently diagnosed cancer in women [4], and mammography screening reduces breast cancer mortality when high coverage is achieved within organized programs [5]. In Latin America and the Caribbean, both cancers remain among the leading causes of cancer death in women [6], and in Colombia approximately one-third of breast cancers are diagnosed at stage III or higher [7],

In Colombia, screening is delivered through the General System of Social Security in Health, which combines a contributory scheme for formal-sector workers and their families with a subsidized scheme for the low-income population [8]. National guidelines recommend cytology every three years for women aged 25–29 years, HPV testing every five years for women aged 30–65 years, and biennial mammography for women aged 50–69 years [9]. Although insurance coverage is nearly universal, access to preventive services may differ between schemes because the health insurers (Entidades Promotoras de Salud, EPS), provider networks, and administrative barriers differ. These differences have consequences: in the subsidized scheme, breast cancer is diagnosed at more advanced stages and survival is lower [10], and cervical cancer mortality increased between 2013 and 2020 while it stabilized in the contributory scheme [11],

Three population groups have received growing policy attention but have little population-based evidence on screening. First, Colombia hosts the largest population of Venezuelan migrants in the world, many with irregular status and limited insurance coverage; the available evidence on their preventive care comes from evaluations of the regularization policy, which showed that insurance enrollment increases health service use among Venezuelan women [12], and from local cohorts [13]. Second, 16.5% of ENDS 2025 respondents self-identify as victims of the armed conflict [14], a group with documented barriers to health care access [15]. Third, women with disabilities face physical and communication barriers to screening [16,17]. The ENDS 2025 is the first edition to include a migration module focused on the Venezuelan population and a chapter on armed conflict and health [14], which allows these groups to be studied with national representativeness.

The official ENDS 2025 report describes crude differences in HPV vaccination and screening knowledge by area of residence, insurance scheme, ethnicity, and wealth [14], but it does not adjust for confounders or examine migration status, victimization, or disability as determinants of screening. In low- and middle-income countries, screening is concentrated among women with higher socioeconomic status and better access to care [18]. This study adopts the WHO conceptual framework on the social determinants of health, which distinguishes structural determinants (socioeconomic position, ethnicity, migration status) from intermediary determinants, including the health system [19], and complements it with Andersen’s behavioral model of health service use, which separates predisposing, enabling, and need factors [20]. From a social determinants of health perspective, this study aimed to estimate the prevalence of overdue cervical and breast cancer screening among Colombian women and to assess its association with structural and intermediary social determinants, with emphasis on health insurance scheme, migration status, armed-conflict victimization, and disability.

## Materials and methods

### Study design and data source

We conducted an analytical cross-sectional study using the anonymized microdata of the ENDS 2025, carried out by the Colombian Ministry of Health and Social Protection. The survey used a three-stage, stratified, cluster probability sample of private households, representative of 6 regions, 16 subregions, 32 departments, and Bogotá, in urban and rural areas. Fieldwork took place between 25 May 2024 and 20 January 2025; 42,561 households and 115,534 individuals were surveyed. Women aged 13–69 years and men aged 13–75 years were interviewed individually [14]. The study is reported following the Strengthening the Reporting of Observational Studies in Epidemiology (STROBE) guideline [21] (S1 Checklist).

### Participants

Of 37,634 women aged 21–69 years, the cervical screening analysis included women aged 25–65 years who had ever had vaginal sexual intercourse and had not undergone hysterectomy (n = 25,102); of these, 25,067 had outcome data. The mammography analysis included women aged 50–69 years (n = 16,867), of whom 16,750 had outcome data (Fig 1).

**Fig 1.**
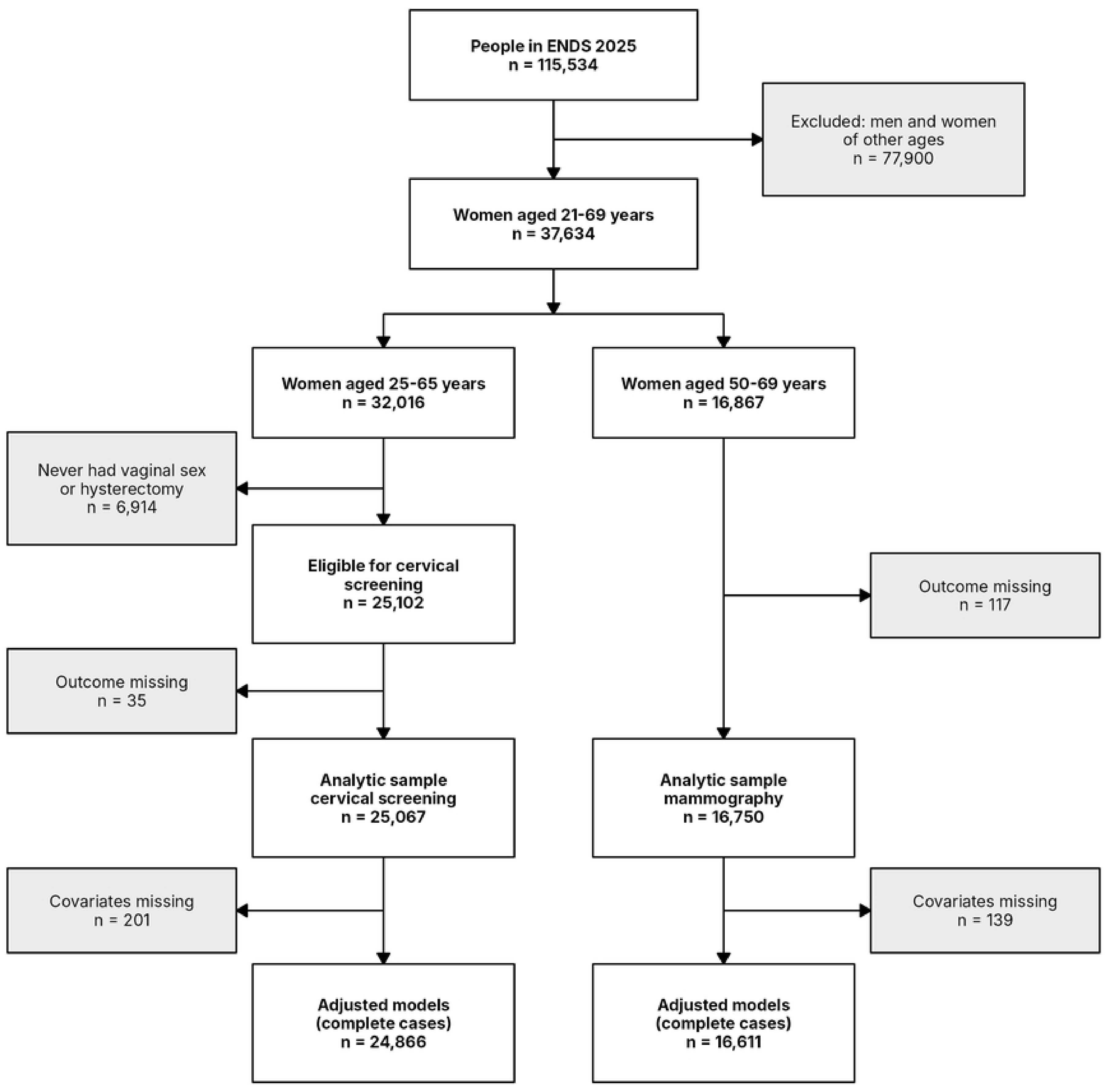
Flow diagram of participant selection, ENDS 2025. Grey boxes show exclusions at each step. Women aged 50–65 years belong to both samples.

### Outcomes

#### Cervical cancer screening

Women were asked whether they had ever had cytology (Papanicolaou test), an HPV test, or visual inspection with acetic acid, and when they had their most recent test (less than 1 year, 1 to less than 3 years, 3–5 years, more than 5 years). The outcome was not being up to date with screening: never having been tested or having had the most recent test 3 or more years earlier. Because the timing question does not identify the type of the most recent test, the 3-year interval was applied to all tests.

#### Breast cancer screening

Women aged 50–69 years were asked whether they had ever had a mammogram and when the most recent one was performed, using the same categories. The outcome was having no mammogram within the past 3 years, including women who had never heard of mammography. The survey categories do not allow the 2-year interval of the national guideline to be applied.

### Exposures and covariates

The main exposures were migration status (born in Venezuela; Colombian returnee or born in another country; non-migrant Colombian); self-identification as a victim of the armed conflict; disability, defined as being unable to perform, or having great difficulty performing, at least one of nine functional activities; and health insurance scheme (contributory, subsidized, special or exception, uninsured). Covariates were age group, area of residence (urban, rural), region, household wealth quintile, educational attainment, ethnic self-identification, and marital status. Because the dataset does not include a wealth index, we constructed one by principal component analysis of household assets, services, and dwelling materials, following the Demographic and Health Surveys (DHS) approach [22]. The first component explained 17.2% of the variance, and quintiles were population-weighted.

### Statistical analysis

All estimates accounted for the complex survey design using person-level sampling weights. The anonymized dataset does not include explicit design stratum or cluster variables. We therefore defined strata as subregion by area of residence and primary sampling units (PSUs) as municipalities, except in the four strata containing a single self-representing municipality (such as Bogotá), where the survey’s sampling selection unit (unidad de selección de muestreo, USM) was used. We report weighted proportions with 95% confidence intervals (95% CIs) and Rao-Scott chi-square tests. Prevalence ratios (PRs) were estimated using Poisson regression with design-based robust variance [23,24], because both outcomes were common and odds ratios would overestimate the associations. Crude and adjusted models were fitted to the same complete-case sample. We assessed the interaction between migration status and insurance scheme with a Wald test and estimated stratified PRs.

Sensitivity analyses included logistic regression, a 5-year interval for cervical screening, a cytology-only outcome, USMs as PSUs nationwide, and victimization defined by enrollment in the Single Registry of Victims (Registro Único de Víctimas). Analyses were performed in R version 4.3.3 with the survey package [25]; the analysis code is available as supporting information (S1 File).

## Ethics statement

This is a secondary analysis of anonymized, publicly available microdata obtained from the Ministry of Health and Social Protection under its terms of use. Under Colombian Resolution 8430 of 1993, it is classified as research without risk. The study was reviewed and approved by the Research Ethics Committee of the Universidad Tecnológica de Pereira (approval code 165-101226, 10 December 2026). The ENDS 2025 obtained written informed consent from all participants. The anonymized microdata were accessed for research purposes on 16 November 2026. The authors had no access to information that could identify individual participants.

## Results

### Participants and prevalence

Of the 115,534 individuals surveyed, 37,634 were women aged 21–69 years. Of the 32,016 women aged 25–65 years, 25,102 met the eligibility criteria for cervical screening (sexual initiation and no hysterectomy) and 25,067 had outcome data; the complete-case sample for the models comprised 24,866 women. In the mammography sample, 16,750 of the 16,867 women aged 50–69 years had outcome data, and 16,611 were complete cases (Fig 1).

The weighted prevalence of not being up to date with cervical screening was 20.4% (95% CI 19.1–21.8), and that of having no mammogram within the past 3 years was 42.4% (95% CI 39.8–45.0) (Table 1). Both followed a social gradient: overdue cervical screening increased from 14.3% in the richest quintile to 27.6% in the poorest, and lack of mammography from 32.4% to 57.9%. The highest prevalences were observed among uninsured women (36.4% and 63.3%), Indigenous women (32.5% and 60.7%), women born in Venezuela (28.8% and 58.4%), and women in the Orinoquía and Amazonía region (28.3% and 56.6%). Among women who did not know that they could request the test from their EPS, 46.1% were not up to date with cervical screening and 82.9% had no recent mammogram (S3 Table).

**Table 1.** Characteristics of the women and weighted prevalence of overdue screening, ENDS 2025.

| Characteristic | Cervical: n (weighted %) | Cervical: not up to date, % (95% CI) | Mammography: n (weighted %) | Mammography: none in 3 years, % (95% CI) |
|---|---|---|---|---|
| Total | 25,067 (100.0) | 20.4 (19.1–21.8) | 16,750 (100.0) | 42.4 (39.8–45.0) |
| **Age, cervical sample (years)**: 25–34 | 6,667 (34.0) | 20.6 (19.1–22.3) |  |  |
| 35–44 | 5,877 (27.2) | 17.7 (16.3–19.2) |  |  |
| 45–54 | 5,808 (20.8) | 19.4 (17.8–21.1) |  |  |
| 55–65 | 6,715 (18.1) | 25.4 (23.2–27.8) |  |  |
| **Age, mammography sample (years)**: 50–59 |  |  | 8,934 (57.0) | 44.4 (41.7–47.1) |
| 60–69 |  |  | 7,816 (43.0) | 39.7 (37.1–42.5) |
| **Area of residence**: Urban | 18,686 (75.8) | 19.2 (17.7–20.9) | 12,580 (77.0) | 39.4 (36.5–42.5) |
| Rural | 6,381 (24.2) | 24.2 (22.0–26.5) | 4,170 (23.0) | 52.2 (49.4–55.0) |
| **Region**: Bogotá | 1,008 (4.4) | 19.0 (16.4–21.8) | 633 (4.4) | 41.5 (37.1–46.0) |
| Atlántica | 7,274 (28.9) | 19.2 (17.3–21.3) | 4,973 (28.1) | 41.0 (35.4–46.9) |
| Oriental | 3,618 (15.0) | 15.1 (13.3–17.1) | 2,534 (15.3) | 38.6 (34.2–43.2) |
| Orinoquía and Amazonía | 3,403 (11.6) | 28.3 (22.6–34.9) | 1,951 (9.7) | 56.6 (46.8–66.0) |
| Central | 6,348 (25.8) | 18.7 (16.3–21.3) | 4,427 (27.9) | 39.5 (36.0–43.1) |
| Pacífica | 3,416 (14.3) | 25.9 (21.7–30.5) | 2,232 (14.7) | 45.2 (37.8–52.8) |
| **Wealth quintile**: Q1 (poorest) | 6,495 (24.4) | 27.6 (25.0–30.4) | 4,199 (23.1) | 57.9 (54.2–61.5) |
| Q2 | 6,663 (26.4) | 20.9 (19.0–22.9) | 4,383 (25.2) | 42.1 (37.2–47.2) |
| Q3 | 4,631 (18.8) | 18.0 (16.5–19.5) | 3,228 (19.8) | 37.5 (34.7–40.4) |
| Q4 | 3,917 (16.3) | 17.0 (15.1–19.1) | 2,637 (16.9) | 36.2 (33.1–39.5) |
| Q5 (richest) | 3,361 (14.1) | 14.3 (12.2–16.7) | 2,303 (15.1) | 32.4 (28.7–36.4) |
| **Educational attainment**: Higher | 6,227 (27.9) | 14.2 (13.0–15.6) | 2,106 (13.1) | 32.6 (29.2–36.2) |
| Secondary | 11,280 (47.1) | 19.7 (18.4–21.2) | 5,914 (36.2) | 36.8 (33.7–40.0) |
| None or primary | 7,560 (25.0) | 28.7 (26.8–30.8) | 8,730 (50.7) | 48.9 (46.3–51.4) |
| **Ethnic self-identification**: None or other | 19,882 (79.9) | 19.2 (18.0–20.5) | 13,425 (80.7) | 41.0 (38.8–43.3) |
| Indigenous | 2,513 (9.2) | 32.5 (28.5–36.8) | 1,537 (8.5) | 60.7 (54.7–66.3) |
| Black, Afro-Colombian, Raizal, or Palenquero | 2,672 (10.9) | 19.3 (16.3–22.8) | 1,788 (10.8) | 38.0 (30.7–45.9) |
| **Health insurance**: Contributory | 7,722 (31.9) | 14.0 (12.8–15.3) | 5,077 (31.8) | 31.2 (28.5–34.0) |
| Subsidized | 16,430 (64.7) | 23.1 (21.7–24.7) | 11,138 (65.5) | 47.5 (45.0–50.1) |
| Special or exception | 304 (1.2) | 12.5 (8.9–17.3) | 263 (1.6) | 31.8 (25.3–39.2) |
| Uninsured | 511 (2.2) | 36.4 (31.4–41.7) | 194 (1.2) | 63.3 (55.2–70.7) |
| **Marital status**: Married or in a union | 14,399 (57.5) | 19.5 (18.0–21.0) | 9,160 (54.5) | 41.2 (38.6–43.9) |
| Not in a union | 10,668 (42.5) | 21.8 (20.4–23.3) | 7,590 (45.5) | 43.8 (41.0–46.6) |
| **Migration status**: Non-migrant Colombian | 24,056 (95.4) | 20.0 (18.8–21.4) | 16,511 (98.6) | 42.1 (39.6–44.7) |
| Born in Venezuela | 953 (4.4) | 28.8 (23.4–34.9) | 198 (1.2) | 58.4 (49.9–66.5) |
| Returnee or born in another country | 58 (0.2) | 31.5 (18.1–48.8) | 41 (0.2) | 59.2 (40.6–75.6) |
| **Armed-conflict victim**: No | 19,796 (79.6) | 19.9 (18.6–21.4) | 13,338 (80.6) | 41.7 (39.0–44.5) |
| Yes | 5,215 (20.4) | 22.3 (20.3–24.4) | 3,376 (19.4) | 44.9 (41.8–48.1) |
| **Disability**: No | 23,766 (95.6) | 20.3 (18.9–21.7) | 15,219 (90.8) | 42.1 (39.5–44.8) |
| Yes | 1,255 (4.4) | 24.0 (20.8–27.5) | 1,504 (9.2) | 44.2 (40.2–48.3) |

*n, unweighted; percentages and prevalences weighted with person-level sampling weights; 95% CIs computed by the logit method under the survey design. Not up to date with cervical screening: no cytology, HPV test, or visual inspection within the past 3 years. "Missing" categories are omitted. Self-rated health and knowledge of the right to request the test are shown in S3 Table. CI, confidence interval; HPV, human papillomavirus.*

### Associated factors

In the adjusted model (Table 2 and Fig 2), being uninsured was the factor most strongly associated with overdue cervical screening (PR 1.91; 95% CI 1.61–2.27) and with lack of mammography (PR 1.66; 1.43–1.92). Enrollment in the subsidized scheme was associated with a 27% and 28% higher prevalence of the two outcomes, respectively, compared with the contributory scheme. The wealth gradient persisted after adjustment: compared with the poorest quintile, all other quintiles had PRs between 0.70 and 0.81. No schooling or primary education only was associated with both outcomes (PR 1.63 for cervical screening and 1.18 for mammography), as were Indigenous self-identification (1.24 and 1.13) and not being in a union (1.19 and 1.09).

**Fig 2.**
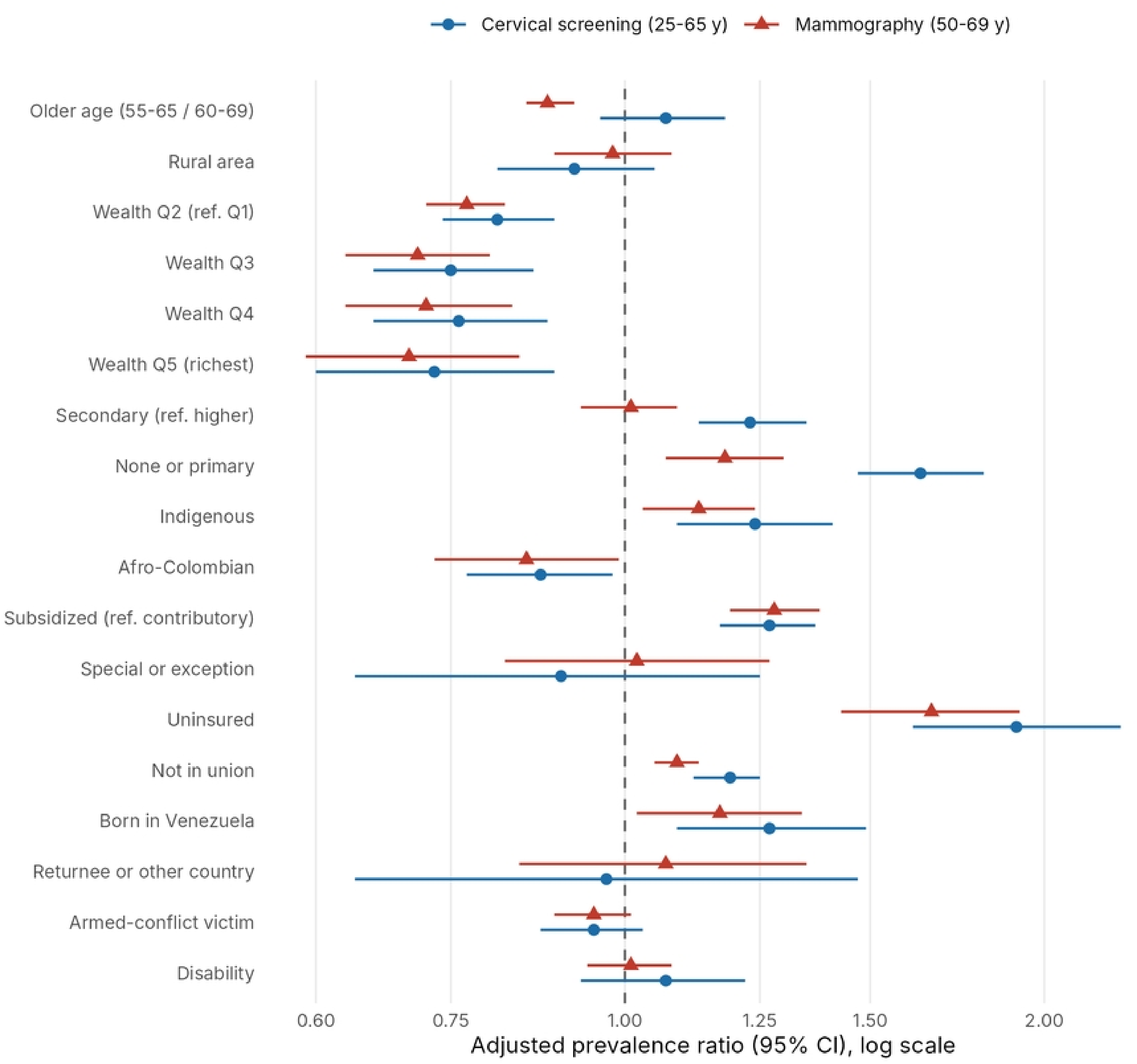
Adjusted prevalence ratios of overdue cervical and breast cancer screening. Modified Poisson regression under the survey design, adjusted for all variables in Table 2 (complete cases: 24,866 and 16,611). The horizontal axis is on a logarithmic scale; the dashed line indicates PR = 1. Regions are omitted for simplicity (see Table 2).

**Table 2.** Adjusted prevalence ratios of overdue screening, ENDS 2025.

| Variable | Cervical: adjusted PR (95% CI) | Mammography: adjusted PR (95% CI) |
|---|---|---|
| Age 35–44 (ref. 25–34) | 0.84 (0.77–0.91) |  |
| Age 45–54 | 0.86 (0.79–0.94) |  |
| Age 55–65 | 1.07 (0.96–1.18) |  |
| Age 60–69 (ref. 50–59) |  | 0.88 (0.85–0.92) |
| Rural (ref. urban) | 0.92 (0.81–1.05) | 0.98 (0.89–1.08) |
| Atlántica (ref. Bogotá) | 0.84 (0.71–1.00) | 0.80 (0.65–0.97) |
| Oriental | 0.68 (0.55–0.84) | 0.76 (0.65–0.88) |
| Orinoquía and Amazonía | 1.08 (0.85–1.36) | 0.96 (0.79–1.16) |
| Central | 0.83 (0.68–1.03) | 0.80 (0.69–0.92) |
| Pacífica | 1.13 (0.90–1.42) | 0.91 (0.76–1.09) |
| Wealth Q2 (ref. Q1, poorest) | 0.81 (0.74–0.89) | 0.77 (0.72–0.82) |
| Wealth Q3 | 0.75 (0.66–0.86) | 0.71 (0.63–0.80) |
| Wealth Q4 | 0.76 (0.66–0.88) | 0.72 (0.63–0.83) |
| Wealth Q5 (richest) | 0.73 (0.60–0.89) | 0.70 (0.59–0.84) |
| Secondary (ref. higher) | 1.23 (1.13–1.35) | 1.01 (0.93–1.09) |
| None or primary | 1.63 (1.47–1.81) | 1.18 (1.07–1.30) |
| Indigenous (ref. none or other) | 1.24 (1.09–1.41) | 1.13 (1.03–1.24) |
| Black, Afro-Colombian, Raizal, or Palenquero | 0.87 (0.77–0.98) | 0.85 (0.73–0.99) |
| Subsidized scheme (ref. contributory) | 1.27 (1.17–1.37) | 1.28 (1.19–1.38) |
| Special or exception scheme | 0.90 (0.64–1.25) | 1.02 (0.82–1.27) |
| Uninsured | 1.91 (1.61–2.27) | 1.66 (1.43–1.92) |
| Not in a union (ref. married or in a union) | 1.19 (1.12–1.25) | 1.09 (1.05–1.13) |
| Born in Venezuela (ref. non-migrant Colombian) | 1.27 (1.09–1.49) | 1.17 (1.02–1.34) |
| Returnee or born in another country | 0.97 (0.64–1.47) | 1.07 (0.84–1.35) |
| Armed-conflict victim | 0.95 (0.87–1.03) | 0.95 (0.89–1.01) |
| Disability | 1.07 (0.93–1.22) | 1.01 (0.94–1.08) |

Women born in Venezuela had a higher prevalence of overdue cervical screening (PR 1.27; 1.09–1.49) and of lack of mammography (PR 1.17; 1.02–1.34). Armed-conflict victimization and disability were associated with cervical screening in the crude analysis (PR 1.12 and 1.20; S4 Table), but not after adjustment (0.95 and 1.07). Rural residence and the Orinoquía and Amazonía region lost their association after adjustment for wealth, education, and insurance. Black, Afro-Colombian, Raizal, or Palenquero women had a slightly lower prevalence than women with no ethnic self-identification (PR 0.87 and 0.85).

### Effect modification by health insurance scheme

The interaction between migration status and insurance scheme was significant (Wald test, p < 0.001). In the contributory scheme, women born in Venezuela did not differ from Colombian women (PR 0.94; 0.55–1.59; 108 Venezuelan women). The gap emerged in the subsidized scheme (PR 1.26; 1.04–1.53; 576 Venezuelan women) and among uninsured women (PR 1.45; 1.09–1.92), a group in which 252 of 508 women had been born in Venezuela.

### Sensitivity analyses

The association with being born in Venezuela persisted when odds ratios were estimated (OR 1.40; 1.12–1.76), when cytology alone was used as the outcome (PR 1.27; 1.10–1.48), and when the USM was used as the PSU nationwide (PR 1.27; 1.13–1.44) (S2 Table). With a 5-year interval, the estimate was smaller and imprecise (PR 1.19; 0.93–1.53), and in this analysis disability was associated with the outcome (PR 1.25; 1.07–1.47). Defining victim status by enrollment in the Single Registry of Victims did not change the result (PR 1.00; 0.91–1.09). Among women who had never been tested, the most frequent reasons were carelessness or lack of motivation, fear, and not considering the test important (S1 Table).

## Discussion

In this nationally representative analysis, one in five Colombian women was not up to date with cervical screening, and more than two in five women aged 50–69 years had no recent mammogram.

In the regional context, 3-year cervical screening coverage in Colombia (79.6%) was higher than that estimated for the Americas (60%) and for South America (48%) in 2019 [26], although the figures are not fully comparable, because our sample excludes women without sexual initiation or with hysterectomy and screening was self-reported.

Health insurance was the most important modifiable determinant: uninsured women had almost twice the prevalence of overdue screening as those in the contributory scheme, and women in the subsidized scheme, who represent two-thirds of the study population, had a 27% higher prevalence, independently of wealth, education, ethnicity, and area of residence. Women born in Venezuela were less likely to be screened, but this gap was concentrated among those enrolled in the subsidized scheme and among the uninsured, and it was not observed in the contributory scheme.

The gradient by insurance scheme suggests that the way insurers organize preventive care, beyond individual socioeconomic position, influences screening. Both schemes cover, in principle, the same screening services [9], so the gap that persists after adjustment points to differences in EPS performance, provider networks, appointment systems, or active outreach. Previous Colombian studies described inequalities in screening by insurance scheme and socioeconomic position using earlier surveys [7,10,27]; our results show that these gaps persist in 2024–2025 and are not explained by wealth or education. Using ENDS 2015, Morales Martínez and Álvarez Roa also found that contributory enrollment and higher education were associated with more regular screening, although their analysis was restricted to ever-screened women and predated large-scale Venezuelan migration [28]. Colombian studies on the underlying mechanisms identify difficulties in obtaining appointments, delayed delivery of results, residence in poor areas, and deficient program follow-up as causes of non-attendance at screening [27,29,30]. The pattern is also consistent with Latin American reviews showing lower mammography use among Indigenous, rural, and uninsured women [31],

Effect modification by insurance scheme is the main novel finding. The lower participation of migrant women is consistent with international evidence: a meta-analysis of studies conducted mostly in Europe found lower adherence to cervical screening among migrant than among native women (OR 0.54; 95% CI 0.42–0.70) [32]. In Colombia, however, the gap depends on the insurance scheme: among women born in Venezuela enrolled in the contributory scheme, who generally have formal employment and regular migration status, screening did not differ from that of Colombian women. The gap appeared among migrant women in the subsidized scheme and among the uninsured, and half of the uninsured women in our sample had been born in Venezuela. This pattern is consistent with local evidence on the limited access to preventive services of Venezuelan migrant women with irregular status [13], and it suggests that regularization and effective insurance enrollment, rather than migrant status itself, are the levers to close the gap. The evaluation of the Temporary Protection Statute showed that regularization increased insurance enrollment among Venezuelan women and that service use decreased only among the uninsured [12], and uninsured migrants report the greatest access difficulties and the highest out-of-pocket payments [33],

Armed-conflict victimization was associated with overdue screening in the crude analysis but not after adjustment, suggesting that the higher prevalence among victims reflects their poorer socioeconomic conditions and greater rurality. Victims enrolled in the Single Registry of Victims may also have preferential access to health programs [34]. Disability was not associated with the main outcomes, although it was associated with overdue cervical screening when the 5-year interval was used; the small number of women with disabilities and the functional, self-reported measurement limit the conclusions. Meta-analyses, based almost entirely on high-income countries, show lower screening among women with disabilities, particularly physical or intellectual disabilities [16,17],

Indigenous women had a higher prevalence of overdue screening for both cancers, which is consistent with qualitative evidence on cultural, linguistic, and health service barriers in Indigenous communities [35]. Knowing that the test can be requested from the EPS showed the largest crude difference. Because this knowledge may lie on the causal pathway between social position and screening, we did not include it in the adjusted models, but it points to health literacy and EPS communication as intervention targets.

### Implications

These findings support three actions: (i) strengthening invitation-based organized screening in the subsidized scheme, with EPS accountability for coverage; (ii) accelerating the regularization and insurance enrollment of Venezuelan migrants, offering screening at the time of enrollment; and (iii) developing culturally adapted strategies for Indigenous women and women with low educational attainment, such as self-sampling for HPV testing [36],

### Strengths and limitations

The main strengths are national representativeness, sample size, the first inclusion of migration and armed-conflict modules in an ENDS, and the use of prevalence ratios with design-based variance, with code available for reproduction. The study has limitations. First, it is cross-sectional, so the associations cannot be interpreted as causal. Second, screening was self-reported and may be overestimated. Third, the survey categories did not allow the recommended 5-year interval for HPV testing or the 2-year interval for mammography to be applied exactly; we used a common 3-year interval and tested the 5-year interval in a sensitivity analysis. Fourth, the anonymized dataset does not include explicit stratum and cluster variables; we approximated them, and alternative specifications yielded similar results. Fifth, the number of women born in Venezuela in the mammography sample was small. Finally, the wealth index was constructed by the authors because it is not included in the dataset.

## Conclusions

Inequalities in cervical and breast cancer screening in Colombia follow the structure of the health insurance system and overlap with migration, education, and ethnicity. Closing the gap for Venezuelan migrant women depends mainly on their effective insurance enrollment. Colombia needs organized screening programs that reach women in the subsidized scheme, uninsured women, and Indigenous women in order to approach the WHO elimination targets.

## Data Availability

No new data were generated by this study. The analysis used the anonymized microdata of the 2025 Colombian National Demographic and Health Survey (ENDS 2025), which are owned by the Colombian Ministry of Health and Social Protection and cannot be redistributed by the authors. Any researcher can obtain them free of charge, under the same conditions as the authors, through the Ministry's microdata request form at https://minsalud.gov.co/salud/epidemiologia-demografia/gestion-conocimiento/Paginas/encuesta-nacional-de-demografia-y-salud.aspx. The authors did not have any special access privileges. All R code needed to reproduce the analysis is provided in S1 File.

## Acknowledgments

We thank the Colombian Ministry of Health and Social Protection for making the ENDS 2025 microdata available.

## Supporting information

**S1 Checklist.** STROBE checklist for cross-sectional studies.

**S1 Table.** Reasons for never having had a cervical screening test or a mammogram, ENDS 2025.

**S2 Table.** Sensitivity analyses.

**S3 Table.** Prevalence of overdue screening by self-rated health and by knowledge of the right to request the test from the EPS, ENDS 2025.

**S4 Table.** Crude prevalence ratios of overdue screening, ENDS 2025.

**S1 File.** R scripts for data preparation and analysis.

